# NULISA singleplex plasma brain-derived pTau217 detects abnormal brain amyloid burden with high accuracy and predicts cognitive decline in an Asian cohort

**DOI:** 10.64898/2026.12.13.26370338

**Authors:** Joyce R. Chong, Saima Hilal, Michael Schöll, Henrik Zetterberg, Narayanaswamy Venketasubramanian, Xiao-Jun Ma, Christopher P. Chen, Mitchell K.P. Lai

**Affiliations:** Department of Pharmacology, Yong Loo Lin School of Medicine, National University of Singapore, Singapore 117599, Singapore; Memory, Aging and Cognition Centre, National University Health Systems, Singapore 117599, Singapore; Wisconsin Alzheimer’s Disease Research Center, School of Medicine and Public Health, University of Wisconsin-Madison, Madison, WI 53705-2221, USA; Saw Swee Hock School of Public Health, National University of Singapore and National University Health System, Singapore 117549, Singapore; Department of Psychiatry and Neurochemistry, Institute of Neuroscience and Physiology, the Sahlgrenska Academy at the University of Gothenburg, 41390 Göteborg, Sweden; Dementia Research Centre, Institute of Neurology, University College London, London WC1N 3BG, UK; Hong Kong Center for Neurodegenerative Diseases, Clear Water Bay, Hong Kong SAR, China; Raffles Hospital, Raffles Neuroscience Centre, Singapore 188770, Singapore; Alamar Biosciences, Inc., Fremont, CA 94538, USA

**Author notes:** Corresponding Authors: Joyce R. Chong, PhD, Wisconsin Alzheimer’s Disease Research Center, School of Medicine and Public Health, University of Wisconsin-Madison, Madison, WI 53705-2221, USA, Mitchell K. P. Lai, PhD, Department of Pharmacology, Yong Loo Lin School of Medicine, National University of Singapore, Unit 09-01, Centre for Translational Medicine (MD6), 14 Medical Drive, Singapore, 117599 Singapore.

## Abstract

**Background:** Plasma phosphorylated Tau217 (pTau217) has demonstrated superior performance as a biomarker of Alzheimer’s disease (AD)-associated brain amyloid pathology, but most assays use detection antibodies which do not discriminate between alternatively spliced brain vs peripheral sources of pT217, and studies have focused on western populations.

**Methods:** We used a novel NULISAqpcr-based singleplex assay which detects brain-derived pTau217 (BD-pTau217) plasma concentrations, and evaluated both its diagnostic and prognostic performance in a longitudinally assessed Asian cohort, of which 217 participants also underwent amyloid positron emission tomography (PET) scans. Outcomes measured were diagnostic performance of plasma BD-pTau217 for identifying PET amyloid positivity (Aβ+), including three-range and binary cutpoints for stratifying Aβ+ risk. Furthermore, associations between BD-pTau217-derived risk groups and longitudinal cognition, together with risk of progression to dementia, were evaluated.

**Results:** Of the 213 participants (mean [SD] age, 73 [7] years; 121 females [57%]), 74 (35%) were PET Aβ+. Plasma BD-pTau217 showed good performance in identifying PET Aβ+ (area under the curve [AUC], 0.956; 95% CI, 0.927-0.985). Detection of PET Aβ+ using either three-range or binary references yielded high sensitivity (three-range, 95%; binary, 92%), specificity (three-range, 95%; binary, 91%), negative predictive value (three-range, 97%; binary: 95%) and positive predictive value (three-range: 90%; binary: 84%). Compared with the BD-pTau217-derived Low-Risk group for amyloid positivity, the High-Risk group exhibited faster cognitive decline and a higher risk of progression to dementia.

**Conclusions:** Risk stratification for brain amyloid pathology using NULISA singleplex plasma BD-pTau217 demonstrates strong diagnostic and prognostic potential, warranting further assessments in independent cohorts.

## INTRODUCTION

Alzheimer’s disease (AD) is the commonest cause of cognitive impairment and dementia in older people, and the occurrence of AD-associated brain amyloid and tau pathology years before overt cognitive symptoms^1^ signifies an unmet need for minimally invasive, accessible biomarkers which can assist with early diagnosis and prognosis. The recent advent of ultrasensitive immunoassay platforms has facilitated rapid advances in the development of blood-based markers of AD pathology.^2^

While recently available plasma phosphorylated Tau 217 (pTau217) assays have demonstrated high diagnostic performance in detecting abnormal brain amyloid burden,^3^ a potential limitation is that most assays use antibody pairs that detect pTau217 from both brain and peripheral sources, effectively measuring “total” pTau217.^4^ Using the NUcleic acid Linked Immuno-Sandwich Assay (NULISAseq™ CNS Disease Panel 120), which enables ultrasensitive, multiplexed relative quantification of multiple plasma pTau species, we recently showed that brain-derived pTau217 (BD-pTau217) demonstrated superior performance in detecting amyloid PET positivity (Aβ+), outperforming other brain-derived and total pTau species.^4^ Although this multiplex assay supports biomarker discovery and within-study comparisons, its relative quantification limits direct comparisons of biomarker thresholds across studies, particularly in the absence of shared calibrators or standardized reference materials. Such limitations may pose challenges for subsequent regulatory approval, for which reproducible measurements, standardized cutoffs, and consistent clinical performance across cohorts are required.

To address this, the current study investigates the utility of an emerging single-plex BD-pTau217 assay that provides absolute quantification of this plasma biomarker. Specifically, we assess the diagnostic performance of plasma BD-pTau217 for detecting PET Aβ+. Furthermore, we evaluate plasma BD-pTau217 reference ranges for PET Aβ+ and assess their prognostic performance in predicting cognitive decline.

## METHODS

### Study cohort

Study participants, plasma BD-pTau217 measurements, and amyloid PET acquisition have been described previously.^5,6^ Briefly, participants recruited from memory clinics and the community in Singapore included individuals who were cognitively normal (CN), cognitively impaired no dementia (CIND), or had dementia (clinically diagnosed as AD or VaD using established criteria). Longitudinal cognitive function was measured with the Mini-Mental State Examination (MMSE) or Clinical Dementia Rating-Sum of Boxes (CDR-SB) scores.

### Plasma and imaging biomarkers

The singleplex plasma BD-pTau217 was measured using the NULISAqpcr™ BD-pTau217 assay on the ARGO™ HT platform (Alamar Biosciences Inc., Fremont, CA, USA). Amyloid PET status was based on visual read of [^11^C] Pittsburgh Compound B (n = 184) or [^18^F] Flutafuranol (n = 29) imaging as previously described.^7^ There was a mean ± SD interval of 35 ± 24 months between blood collection and PET imaging. Cerebrovascular disease (CeVD) burden was measured using magnetic resonance imaging on a 3T Siemens Magnetom Trio Tim scanner, with significant CeVD (CeVD+) defined as total number of cortical infarcts ≥1, and/or total number of lacunes ≥2 and/or total number of cerebral microbleeds ≥2 and/or Fazekas score ≥2.^8^

### Data analysis

Statistical analysis was performed using SPSS (v29, IBM, Armonk, NY, USA) and R (v4.4.0, R Project for Statistical Computing). Differences in plasma BD-pTau217 levels among groups stratified by clinical diagnosis (CN, CIND, dementia) and Aβ PET status (Aβ-, Aβ+) were assessed using Kruskal-Wallis tests followed by *post-hoc* Dunn’s test with Bonferroni correction. Diagnostic performance for detecting PET Aβ+ was assessed using the area under the receiver-operating characteristic curve (AUC). To determine the reference ranges for PET Aβ+, we used a three-range strategy comprising a lower reference point to rule out AD (95% sensitivity; low-risk for PET Aβ+) and a higher reference point to rule in AD (95% specificity; high-risk for PET Aβ+). Alternatively, a binary reference point for PET Aβ+ was derived by setting at 90% specificity with as high a sensitivity as possible^9^. To assess the associations between plasma BD-pTau217-derived risk groups with longitudinal cognitive performance, we used linear mixed-effects (LME) models with MMSE or CDR-SB as outcome, including as predictors the plasma BD-pTau217-derived risk groups, time, age, sex and years of education, as well as an interaction between risk groups and time. The model contained random intercepts and random slopes, and time was modeled as a continuous variable. Plasma BD-pTau217-derived risk groups were entered as dichotomous variable (Group 1: low-risk, Group 2: high-risk). To assess the associations between plasma BD-pTau217-derived risk groups and risk of progression to dementia, we used Cox proportional hazards regression models, adjusting for age, sex and education. For all analyses, *P*-values < 0.05 were considered statistically significant.

## RESULTS

Of the 213 participants (mean [SD] age, 73 [7] years; 121 females [57%]; 44 CN [21%], 107 CIND [50%], and 62 dementia [29%]), 74 (35%) were PET Aβ+ (**supplemental table 1**). When stratified by clinical diagnosis and Aβ PET status, plasma BD-pTau217 levels were significantly higher in the Aβ+ participants as compared with the Aβ- participants, across all diagnostic groups, including CN (percentage increase = 260%, *P* = 0.006), CIND (percentage increase = 406%, *P* < 0.001), and dementia (percentage increase = 754%, *P* < 0.001, **supplemental figure 1**).

Plasma BD-pTau217 showed excellent performance in identifying PET Aβ+ (AUC, 0.956; 95% CI, 0.927-0.985). Considering the wide interval between amyloid PET and blood collection, we performed sensitivity analysis in a subset of participants who underwent amyloid PET within three years of blood collection (Aβ-, n = 69; Aβ+, n = 45). BD-pTau217 consistently achieved a high AUC of 0.950 (95% CI, 0.906-0.994). Next, given the high prevalence of cerebrovascular disease (CeVD) burden in the Singapore cohort (CeVD+, n = 142 [67%]), which may influence plasma biomarker performance,^10,11^ we also examined the potential effect of CeVD burden on the diagnostic performance of BD-pTau217. When stratified by CeVD status, BD-pTau217 showed comparable performance in CeVD- individuals (Aβ-, n = 46; Aβ+, n = 25; AUC, 0.950; 95% CI, 0.892-1.00) vs. CeVD+ individuals (Aβ-, n = 93; Aβ+, n = 49; AUC, 0.961; 95% CI, 0.934-0.989; *P* = 0.72), demonstrating outstanding diagnostic performance in both groups.

Detection of PET Aβ+ using a three-range (upper threshold, ≥ 0.625 pg/mL; lower threshold, ≤ 0.356 pg/mL) or binary reference (≥ 0.411 pg/mL) yielded high sensitivity (three-range, 95%; binary, 92%), specificity (three-range, 95%; binary, 91%), negative predictive value (three-range, 97%; binary, 95%) and positive predictive value (three-range, 90%; binary, 84%, **figure 1**). For the three-range reference, only 9% of the participants (n = 18) were classified as intermediate-risk.

**Figure 1.**
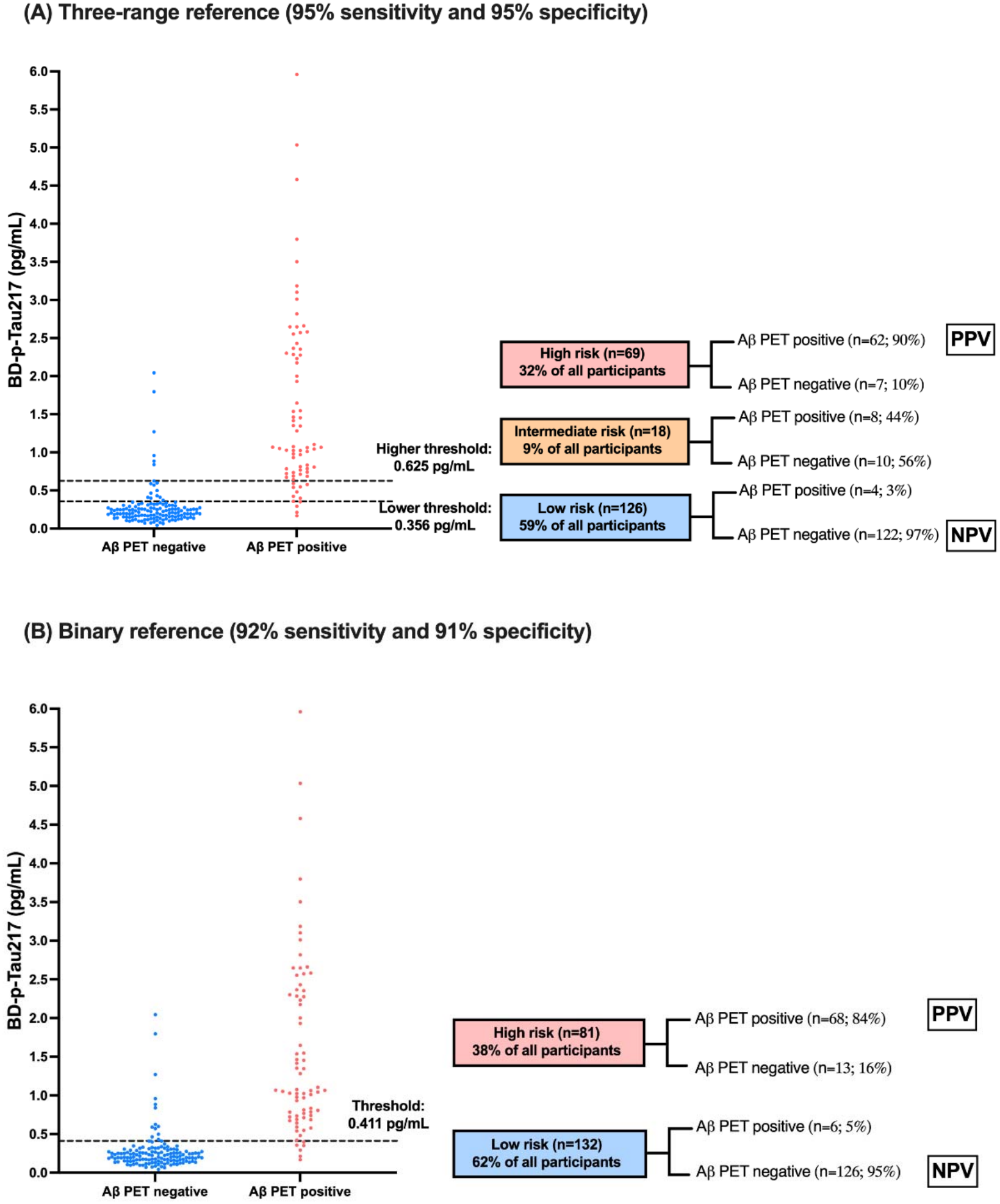
Three-range and binary references for Aβ-PET positivity using NULISA singleplex plasma BD-pTau217. Abbreviations: BD, brain-derived; NPV, negative predictive value; NULISA, NUcleic acid Linked Immuno-Sandwich Assay; PET, positron emission tomography; PPV, positive predictive value Figure shows distribution of plasma BD-pTau217 levels. The blue dots corresponded to individuals who are Aβ-PET negative and red dots to individuals who are Aβ-PET positive. In the three-range reference (A), the lower dashed line demonstrates where the 95% sensitivity low-risk threshold falls on the distribution, with the upper line corresponding to the 95% specificity high-risk threshold. In the binary reference (B), the dashed line demonstrates the threshold derived by setting at 90% specificity with as high a sensitivity as possible. On the right of each graph, the flowchart demonstrated the overall accuracy of each workflow.

We next assessed the prognostic utility of the plasma BD-pTau217-derived three-range reference (**figure 2A and 2B**). Participants underwent annual cognitive assessments for up to 5 years (mean [SD] follow-up duration = 52 [13] months, relative to blood collection). Compared with the BD-pTau217-derived low-risk group, the high-risk group exhibited faster cognitive decline (MMSE, β = -0.858, *P* < 0.001; CDR-SB, β = 0.802, *P* < 0.001). We also assessed the prognostic utility of the plasma BD-pTau217-derived binary reference and observed similar results (**figure 2C and 2D**; MMSE, β = -0.728, *P* < 0.001; CDR-SB, β = 0.698, *P* < 0.001).

**Figure 2.**
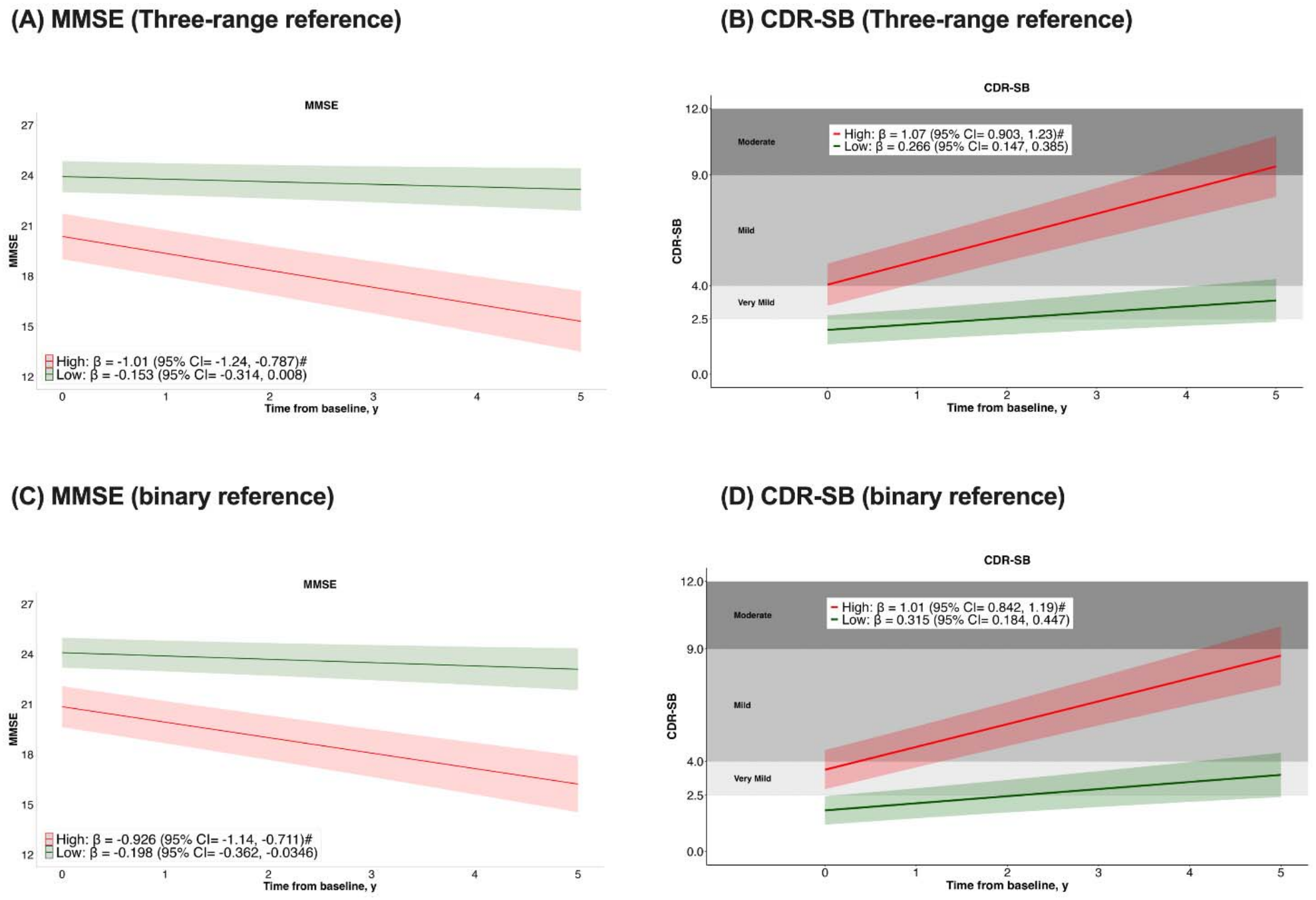
Prognostic performance of NULISA singleplex plasma BD-pTau217-derived risk groups. Abbreviations: BD, Brain-derived; MMSE, CDR-SB, Clinical Dementia Rating Sum of Boxes; Mini-Mental State Examination; NULISA, NUcleic acid Linked Immuno-Sandwich Assay; PET, positron emission tomography Associations between NULISA singleplex plasma BD-pTau217-derived risk groups with longitudinal cognitive performance. Trajectory plots indicate the mean longitudinal trajectories (solid line) of MMSE (A and C) and CDR-SB (B and D), and associated 95% confidence intervals (shaded areas), estimated with linear-mixed effects models. Trajectories are stratified based on BD-pTau217-derived risk groups for PET Aβ positivity (low-risk [green] vs high-risk [red]; derived from the three-range reference [A and B] or binary reference [C and D]). For CDR-SB, shaded background regions indicate dementia severity categories based on CDR-SB thresholds from^13^: 2.5–4.0 (very mild), 4.5–9.0 (mild), 9.5–15.5 (moderate), and 16.0– 18.0 (severe). ^#^ Indicates longitudinal trajectories that are significantly different from low-risk group (*P* < 0.001)

Among the 151 dementia-free participants at baseline, 33 (22%) developed dementia (mean [SD] follow-up duration = 54 [11] months, relative to blood collection). Using the three-range reference, 59% (22/37) of the high-risk group developed dementia compared to 6% (6/98) in the low-risk group, and 31% (5/16) in the intermediate-risk group. Cox regression (**supplemental table 2A**) showed an increased risk of progression to dementia in the high-risk group (hazard ratio [HR], 7.17, 95% CI, 2.70-19.0, *P* < 0.001) compared to the low-risk group. We also evaluated the binary reference and observed similar results. 51% (24/47) of the high-risk group developed dementia compared to 9% (9/104) in the low-risk group. Cox regression (**supplementary table 2B**) showed an increased risk of progression to dementia in the high-risk group (HR, 4.38, 95% CI, 1.91-10.0, *P* < 0.001). **Supplemental figure 2** depicts the Kaplan-Meier survival curves.

## DISCUSSION

There has been increasing awareness of the need to validate new dementia blood-based biomarkers in cohorts which represent the intended-use population. Here, we show that a recently developed, ultrasensitive NULISA (NUcleic acid Linked Immuno-Sandwich Assay)-based measurement for plasma BD-pTau217 concentrations yielded excellent diagnostic performance in detecting PET Aβ+ in an Asian cohort with a high prevalence of concomitant CeVD (AUC ≥ 0.950), corroborating a recent study.^12^ The AUC also exceeded that previously reported for total-pTau217 in the same cohort (AUC = 0.935).^4^ Using either three-range or binary reference, BD-pTau217 achieved high sensitivity (≥ 90%), specificity (≥ 90%), NPV (≥ 95%), and PPV (≥ 84%). Individuals classified as high-risk based on plasma BD-pTau217 exhibited faster cognitive decline and had a higher risk of progressing to dementia. These findings highlight the diagnostic and prognostic potential of plasma BD-pTau217, and support the use of blood-based markers as screening tools to select high-risk individuals for inclusion in anti-amyloid therapies. Furthermore, the low proportion of participants designated as intermediate-risk (<10%) in three-range cutoffs of BD-pTau217 minimizes the number of patients who had to undergo expensive or invasive confirmatory studies (PET or CSF measures). However, the current findings and proposed cutoffs may not generalize to cohorts with different demographics or comorbidity profiles, and validation in larger, more diverse independent cohorts is warranted.

## Data Availability

All data produced in the present study are available upon reasonable request to the authors

## Contributors

JRC: Conceptualization, Methodology, Formal analysis, Validation, Data curation, Writing – Original Draft. SH, MS, HZ, NV, XJM: Investigation, Resources, Writing – Review & Editing. CPC: Investigation, Resources, Supervision, Funding acquisition, Writing – Review & Editing. MKPL: Conceptualization, Methodology, Validation, Data curation, Supervision, Funding acquisition, Writing – Original Draft. MKPL is the principal investigator and taketakes full responsibility for the integrity of the data, analyses and interpretation.

## Patient consent for publication

Not applicable.

## Ethics approval

Study approval was obtained from Singapore National Healthcare Group Domain-Specific Review Board (2018/00996, 2015/00406, and 2015/00441). Written informed consent was obtained from study participants or their next-of-kin.

## Provenance and peer review

Not commissioned; externally peer reviewed.

## References

1. Jack CR, Jr., Knopman DS, Jagust WJ, et al. Tracking pathophysiological processes in Alzheimer’s disease: an updated hypothetical model of dynamic biomarkers. Lancet neurology. Feb 2013;12(2):207–16. doi:10.1016/s1474-4422(12)70291-0

2. Chong JR, Ashton NJ, Karikari TK, et al. Blood-based high sensitivity measurements of beta-amyloid and phosphorylated tau as biomarkers of Alzheimer’s disease: a focused review on recent advances. J Neurol Neurosurg Psychiatry. Nov 2021;92(11):1231–1241. doi:10.1136/jnnp-2021-327370

3. Therriault J, Brum WS, Trudel L, et al. Blood phosphorylated tau for the diagnosis of Alzheimer’s disease: a systematic review and meta-analysis. Lancet neurology. Sep 2025;24(9):740–752. doi:10.1016/s1474-4422(25)00227-3

4. Chong JR, Hilal S, Venketasubramanian N, et al. Plasma brain-derived p-Tau217 outperforms other p-Tau species in detecting abnormal brain amyloid in an Asian cohort of older people with cerebrovascular disease burden. The Journal of Prevention of Alzheimer’s Disease. 2026/08/01/2026;13(7):100615. doi:10.1016/j.tjpad.2026.100615

5. Lim MJ, Cheung CY, Chong JR, et al. HARMONISATION -A multimodal prospective study of vascular cognitive impairment in multi-ethnic Asians: Cohort profile, progress, current contributions, and future impact. Journal of Alzheimer’s disease : JAD. Dec 2025;108(4):1452–1474. doi:10.1177/13872877251389006

6. Chong JR, Hilal S, Tan BY, et al. Clinical utility of plasma p-tau217 in identifying abnormal brain amyloid burden in an Asian cohort with high prevalence of concomitant cerebrovascular disease. Alzheimer’s & dementia : the journal of the Alzheimer’s Association. Feb 2025;21(2):e14502. doi:10.1002/alz.14502

7. Chong JR, Ashton NJ, Karikari TK, et al. Plasma P-tau181 to Aβ42 ratio is associated with brain amyloid burden and hippocampal atrophy in an Asian cohort of Alzheimer’s disease patients with concomitant cerebrovascular disease. Alzheimer’s & dementia : the journal of the Alzheimer’s Association. Oct 2021;17(10):1649–1662. doi:10.1002/alz.12332

8. Saridin FN, Chew KA, Reilhac A, et al. Cerebrovascular disease in suspected non-Alzheimer’s pathophysiology and cognitive decline over time. European journal of neurology. Jul 2022;29(7):1922–1929. doi:10.1111/ene.15337

9. Palmqvist S, Warmenhoven N, Anastasi F, et al. Plasma phospho-tau217 for Alzheimer’s disease diagnosis in primary and secondary care using a fully automated platform. Nat Med. Jun 2025;31(6):2036–2043. doi:10.1038/s41591-025-03622-w

10. Chong JR, Chai YL, Yam ATY, et al. Association of plasma GFAP with elevated brain amyloid is dependent on severity of white matter lesions in an Asian cognitively impaired cohort. Alzheimers Dement (Amst). Apr-Jun 2024;16(2):e12576. doi:10.1002/dad2.12576

11. Schöll M, Verberk IMW, Del Campo M, et al. Challenges in the practical implementation of blood biomarkers for Alzheimer’s disease. Lancet Healthy Longev. Oct 2024;5(10):100630. doi:10.1016/j.lanhl.2024.07.013

12. Jiang Y, Zheng W, Xia Z, et al. Head-to-head comparison of brain-derived pTau217 and total pTau217 for brain amyloid and tau pathology classification. Proc Natl Acad Sci U S A. Mar 10 2026;123(10):e2536792123. doi:10.1073/pnas.2536792123

13. O’Bryant SE, Lacritz LH, Hall J, et al. Validation of the new interpretive guidelines for the clinical dementia rating scale sum of boxes score in the national Alzheimer’s coordinating center database. Arch Neurol. Jun 2010;67(6):746–9. doi:10.1001/archneurol.2010.115

