## Supplemental for "NULISA singleplex plasma brain-derived pTau217 detects abnormal brain amyloid burden with high accuracy and predicts cognitive decline in an Asian cohort"

#### Supplementary Materials

##### Supplemental table 1. Characteristics of study participants[a]

| | Aβ PET negative (Aβ-)[b] | Aβ PET positive (Aβ+)[b] | *P*-value[d] |
|---|---|---|---|
| n | 139 | 74 | |
| Age, years, mean (SD) | 72 (7) | 75 (7)* | 0.009 |
| Female, n (%) | 66 (48) | 55 (74)* | <0.001 |
| Education, years, mean (SD) | 8.1 (5) | 7.2 (5) | 0.239 |
| *APOE4* carrier, n (%) | 25 (18) | 37 (50)* | <0.001 |
| MMSE, median (IQR) | 25 (6) | 21 (8)* | <0.001 |
| **Clinical diagnoses** | | | <0.001 |
| CN, n (%) | 36 (26) | 8 (11)* | |
| CIND, n (%) | 70 (50) | 37 (50) | |
| AD, n (%) | 16 (12) | 26 (35)* | |
| VaD, n (%) | 17 (12) | 3 (4) | |
| **Vascular risk factors** | | | |
| Hypertension, n (%) | 100 (72) | 45 (61) | 0.097 |
| Hyperlipidemia, n (%) | 105 (76) | 51 (69) | 0.299 |
| Diabetes mellitus, n (%) | 47 (34) | 21 (28) | 0.418 |
| Cardiovascular disease, n (%) | 12 (9) | 3 (4) | 0.214 |
| **Significant CeVD, n (%)**[c] | 93 (67) | 49 (66) | 0.919 |
| **Singleplex plasma BD-pTau217**, pg/mL, median (IQR) | 0.210 (0.1) | 1.07 (1.6)* | <0.001 |

Abbreviations: AD, Alzheimer’s disease; BD, brain-derived; CeVD, cerebrovascular disease; CIND, cognitive impairment no dementia; CN, cognitively normal; IQR, interquartile range; MMSE, Mini-Mental State Examination; NULISA, NUcleic acid Linked Immuno-Sandwich Assay; PET, positron emission tomography; PiB, Pittsburgh compound B; SD, standard deviation; VaD, vascular dementia.

[a] Table of demographic and clinical characteristics using data from the blood collection visit (age, sex, years of education, *APOE4* carrier status, MMSE, clinical diagnosis) and baseline (vascular risk factors and CeVD status).

[b] Amyloid PET status was based on visual read of [$^{11}C$]PiB (n = 184) or [$^{18}F$]Flutafuranol (n = 29) imaging.

[c] Significant CeVD was defined as total number of cortical infarcts ≥1, and/or total number of lacunes ≥2 and/or total number of cerebral microbleeds ≥2 and/or Fazekas score ≥2.

[d] *P*-values are derived from chi-square tests for categorical variables, and from independent-sample t-test or Mann-Whitney U test for normally distributed or skewed continuous variables, respectively.

*Significant difference between Aβ PET negative and Aβ PET positive

### Supplemental table 2. Cox regression analyses of risk for progression to dementia[a]

#### (A) NULISA singleplex plasma BD-pTau217-derived risk groups based on three-range reference

| Progression to dementia (Outcome) | | | | | |
|---|---|---|---|---|---|
| **Risk of amyloid PET positivity** | **Stable, n (%)** | **Declined, n (%)** | **Hazard ratio** | **95% CI** | ***P*-value** |
| Low-risk (n=98) | 92 (94) | 6 (6) | | Reference | |
| High-risk (n=37) | 15 (41) | 22 (59) | **7.165** | **2.699, 19.020** | **<0.001** |

#### (B) NULISA singleplex plasma BD-pTau217-derived risk groups based on binary reference

| Progression to dementia (Outcome) | | | | | |
|---|---|---|---|---|---|
| **Risk of amyloid PET positivity** | **Stable, n (%)** | **Declined, n (%)** | **Hazard ratio** | **95% CI** | ***P*-value** |
| Low-risk (n=104) | 95 (91) | 9 (9) | | Reference | |
| High-risk (n=47) | 23 (49) | 24 (51) | **4.379** | **1.909, 10.048** | **<0.001** |

Abbreviations: BD, brain-derived; CI, confidence interval; CIND, cognitive impairment no dementia; CN, cognitively normal; NULISA, NUcleic acid Linked Immuno-Sandwich Assay; PET, positron emission tomography

[a] Cox regression of progression to dementia in follow-up among non-dementia participants (CN + CIND). Participants were stratified by risk of amyloid PET positivity (low-risk versus high-risk), derived based on (A) the three-range reference or (B) the binary reference of the NULISA singleplex plasma BD-pTau217. Cox regression model adjusted for age, sex and education.

### Supplemental figure 1. NULISA singleplex plasma BD-pTau217 by clinical diagnosis and Aβ-PET status

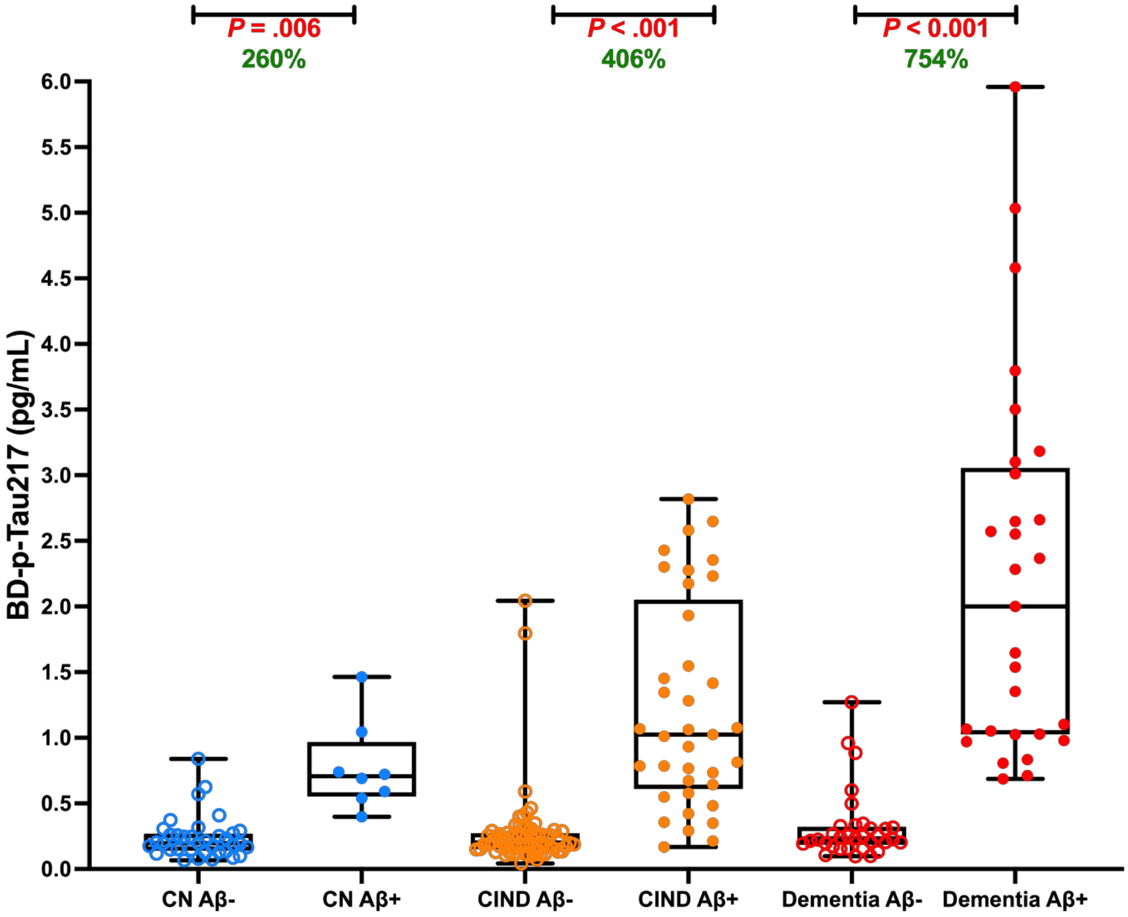


Abbreviations: BD, brain-derived; CN, cognitively normal; CIND, cognitive impairment no dementia; NULISA, NUcleic acid Linked Immuno-Sandwich Assay; PET, positron emission tomography

NULISA singleplex plasma BD-pTau217 levels by clinical diagnosis and Aβ-PET status. *P*-values derived from Kruskal–Wallis tests followed by post hoc Dunn’s tests with Bonferroni correction. Within each clinical diagnostic group, the percentage increase of plasma BD-pTau217 levels in the amyloid-positive (Aβ+) group from the amyloid-negative (Aβ-) group is shown in green (percentage increase = [(Median Aβ+ - Median Aβ-) / Median Aβ-] × 100%). Red indicates significant *P*-values. The horizontal line inside each box indicates the median, the outer bounds of boxes represent lower and upper quartiles, and whiskers extend to the minimum and maximum data points in each group; circles indicate observed data points.

### Supplemental figure 2. Kaplan-Meier survival curve for progression to dementia

**(A) Plasma BD-p-Tau217-derived risk groups based on three-range reference**

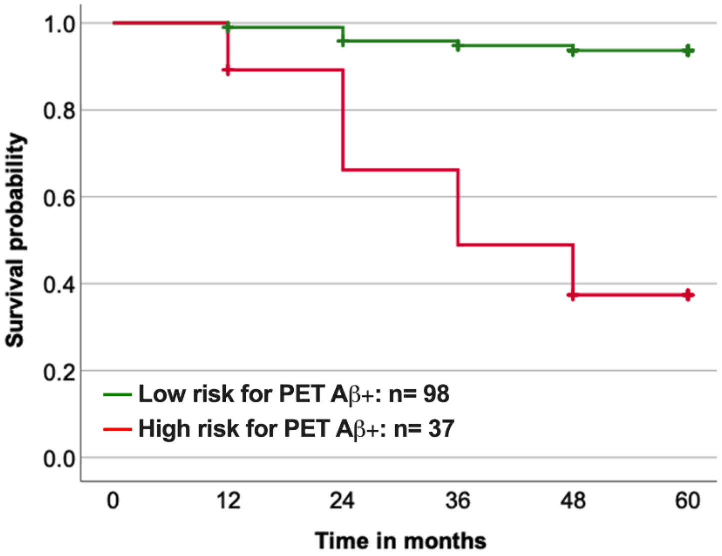



**(B) Plasma BD-p-Tau217-derived risk groups based on binary reference**

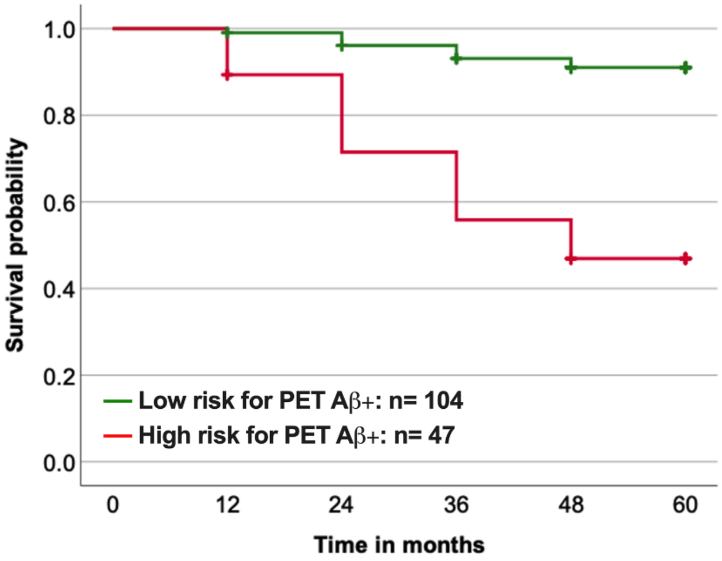



Abbreviations: BD, brain-derived; CIND, cognitive impairment no dementia; CN, cognitively normal; NULISA, NUcleic acid Linked Immuno-Sandwich Assay; PET, positron emission tomography

Kaplan-Meier survival curves reflecting progression to dementia among non-dementia participants (CN + CIND). Participants were stratified by risk of amyloid PET positivity (low-risk versus high-risk), derived based on (A) the three-range reference or (B) the binary reference of the NULISA singleplex plasma BD-pTau217.
